# Capturing the health-system impacts of extreme temperatures: a modelling framework using the *Thanzi La Onse* model

**DOI:** 10.64898/2026.12.26.26371507

**Authors:** Rachel E. Murray-Watson, Tara D. Mangal, Naomi M. Fuller, Margherita Molaro

## Abstract

Extreme temperatures affect health directly, but also have indirect impacts mediated by the health system. Heat-related illness can increase demand for care and strain health-system resources; healthcare workers may themselves become ill, reducing service capacity; and individuals’ healthcare-seeking behaviour may change. Most models of heat and health capture only the first of these pathways and cannot estimate the population health consequences of missed or delayed care. Here, we set out a framework for representing each pathway in the Thanzi La Onse (TLO) model, an individual-based model of the demography, epidemiology and health system of Malawi, using Wet Bulb Globe Temperature (WBGT) as a measure of heat stress. We additionally identify the data required to parameterise each pathway. As a proof of concept, we implement one pathway: changes in the use of five services (antenatal care, postnatal care, family planning, outpatient attendance and cervical screening) associated with WBGT in routine health facility data, projected over 2026–2040 under three emissions scenarios and three climate models. We estimate that 1.1–3.4 in every 100 appointments for these services are delayed or cancelled, with DALYs ranging from 0.1% lower to 3.7% higher than in a scenario without WBGT-mediated disruptions. The consequences extend beyond the initial disruption: for example, family planning appointments fell by 14%, as cancelled appointments led women to discontinue contraception and miss subsequent appointments. The largest increases in DALYs were observed for acute childhood illnesses and neonatal and maternal disorders, potentially reflecting the short windows in which care could be delivered. Our assumptions about the extent of disruption and patients’ subsequent healthcare-seeking behaviour had a greater influence on results than the choice of emissions scenario or climate model, highlighting where additional data would most improve estimates. By linking climate-related disruptions to healthcare with their downstream consequences for population health, this framework provides a basis for evaluating how health systems can adapt to rising temperatures and where investments in resilience may have the greatest health benefits.

## 1 Introduction

Climate-related extreme temperature events present a myriad of health-related problems in low- and middle-income countries. Previously, they have been associated with worsened cardiometabolic diseases [32], pregnancy outcomes [34, 23, 2], and mental health [14, 16], amongst other conditions [9]. Alongside these direct health impacts, there is also emerging evidence pointing to the detrimental impact this has on health systems. With increased illness comes increased strain on health systems, particularly those that are already pressured by existing disease burdens. During heatwaves, more patients seek care in accident and emergency (A&E) departments, perhaps causing a reallocation of resources away from other acutely ill patients [1].

Other aspects of health care seeking behaviour change, too. Though the evidence is limited, two studies have found that the proportion of missed appointments increases for adult primary care and paediatric preventive visits in and around Philadelphia, USA, when temperatures are extremely hot (or cold)[7, 21]. An additional, important consideration is the wellbeing of the healthcare workers: several studies show that, alongside suffering the negative health consequences of high temperatures, health care workers are less able to deliver care [18, 19, 33]. However, the health impact of these disruptions is not well classified.

In particular, where studies do examine changes in demand for care, they often fail to capture the public health impacts of these changes. There are few exceptions (e.g. [1]), but they are limited to what is observable in the hospital system, and cannot account for the longer-term health consequences. However, single-event disruptions can have multiple and multifaceted consequences: changes in the number of vaccinated children will impact the prevalence of infectious diseases, necessitating more health resources; overwhelmed hospital staff may shorten consultation times, worsening quality of care; longer waiting times may reduce the number of patients seen, with the most marginalised in society less likely to be able to seek care and facing a possible deterioration in their condition, and so on. These studies are also retrospective, describing the response to past heat in today’s population and health system. Projecting the impact of future heat requires accounting for everything else that will change alongside the climate: the trajectory of warming under different emissions scenarios, the size and age structure of the population, the incidence of diseases and the prevalence of their risk factors, which will change regardless of climate, and the capacity of the health system to deliver care. The same missed appointment will have different consequences in a population where HIV is less common, or in a health system with more health workers to absorb catch-up demand.

Few tools can handle these complex feedback effects. In this study, we propose the *Thanzi La Onse* (TLO) model as one such resource. The TLO model is a combined individual-based demographic, epidemiological, and health systems model calibrated to Malawi. By capturing the dynamic interactions between these components, it can account for these disruptions in an internally self-consistent manner: if a child does not receive the MR vaccine, they then have a higher risk of developing measles, which can in turn lead them to infect others. Each of these cases then needs care, and the health worker time and consumables used to provide it are no longer available to other patients.

Indeed, the TLO model has already been adapted to allow for precipitation-mediated disruptions to healthcare [26], finding that initial missed appointments often had a cascading effect, causing patients to drop out of care and miss subsequent appointments. In terms of health consequences, acute illnesses such as lower respiratory infections and neonatal disorders had the highest burden associated with them. Though only for precipitation, and only considering appointments that were delayed and cancelled (i.e., not illnesses induced by precipitation such as flood-related injuries), this study showed the utility of TLO in linking a weather-related disruption and public health outcomes.

In this study, we outline a framework for including temperature-related disruptions to the TLO model. As our metric of thermal discomfort, we chose to use the Wet Bulb Globe Temperature (WBGT), the international standard metric for heat stress that is extensively used in research [**?**, 3]. Combining temperature, humidity, and a variety of other metrics, it goes further than temperature in accounting for how the body can cool itself, its exposure to direct radiant heat, and the impact of cooling factors such as wind. Although WBGT is given in degrees Celsius, it is not the temperature a thermometer would show, and its values are not directly comparable with air temperatures: in US National Weather Service guidance, for example, WBGT values of 32.2°C and above fall in the highest of five heat-stress categories [28]. High WBGT can affect health and health care through several pathways. It is a risk factor for a range of diseases and conditions considered in TLO (e.g. premature births, depression, and cardiovascular diseases); it can reduce the capacity of healthcare workers to deliver care; and it may change how individuals seek care, through their willingness to walk to a clinic, or the resources they have access to if a heatwave means a poor harvest. TLO already represents each of these processes, so each pathway can be included by adding WBGT to the relevant part of the model. What is currently missing is the data to parameterise them: condition-specific exposure–response estimates, how high WBGT affects the number of appointments healthcare workers can handle each day, and why individuals miss appointments in extreme heat. Modelling these pathways can show which of these gaps matter most for health outcomes, and how sensitive the results are to the assumptions made in the meantime, helping to direct where new data are most needed.

As WBGT is a risk factor for a range of diseases and conditions considered in TLO (e.g. premature births, depression, and cardiovascular diseases), condition-specific exposure–response estimates would be needed. Data on how high WBGT impacts the capacity of healthcare workers would be required to constrain how many appointments are handled in the model each day. And how individuals respond to high WBGT in terms of their willingness to walk to a clinic, or the resources they have access to if a heatwave means poor harvest.

Accounting for these different mechanisms of disruptions, how both the patients and health system respond, and showing how they can impact health, can help to identify targets for adaptation and intervention. This can also provide insights into where data is lacking, and inform future studies. The purpose of this paper is to outline how the integration of these dynamics into the model would take place, the data requirements necessary, and provide a simple proof-of-concept example considering only disruptions to care (i.e. where appointments do not occur because of a high WBGT). In this example, we treat the reduction in service use associated with high WBGT as a change in care-seeking, and health workers’ time is not limited, so disrupted appointments do not compete with other care for staff; WBGT-related changes in health need and in the capacity of health workers, which TLO can also represent, are set out as part of the framework but left to future work.

## 2 The TLO Model

As introduced, the *Thanzi La Onse* (TLO) model is a whole-system individual-based model that accounts for the demography, epidemiology, and health system of Malawi. It dynamically accounts for 81% of deaths and 79% of DALYs, with the probability of each condition emerging based on a range of lifestyle, socioeconomic, or demographic factors. Full details of the model can be found in [10].

Individuals in the model receive care via so-called Health System Interaction Events (HSIs). In the model, the HSI will happen in a specific “Facility”, depending on the healthcare seeking behaviour and any previous referrals. The facilities are characterised by level (e.g. clinic, hospital, health post) and their location, with the simplifying assumption that individuals will seek care in the first instance in their nearest clinic. HSIs are restricted to specific facilities based on the nature of the care needed: those related to surgery, for example, can only occur in hospitals, whereas malaria care can take place in local clinics. Each of these facilities represents a facility as recorded in the District Health Information Software 2 (DHIS2), Malawi’s routine health information system [20].

Whether a HSI can occur at all is dependent on a variety of factors. TLO explicitly accounts for constraints to human resources for health, the availability of consumables, referral patterns between facilities, and available beds. For the sake of this model, these factors are not facility-specific, but rather considered at the district level: that is, all facilities in a district may have a 90% chance on any one day of stocking antimalarials, rather than considering that one clinic may have a 10% chance and another a 100% chance.

### 2.1 Analysis

We restrict our analysis to 2026 – 2040. We used a population of 100,000 individuals (which was later scaled to represent Malawi’s full population).

TLO’s flexibility allows various assumptions to be made around resource use, from the time of healthcare workers to the availability of different medical consumables on each day. As this paper serves to illustrate the potential uses of TLO, in the first instance we only include the simplest assumptions. Importantly, we assume that human resources for health are inexhaustible, and that no HSI will be cancelled for lack of availability of health staff. That is to say, we assume that the deficits observed in the DHIS2 data linked to WBGT are due to changes in healthcare seeking behaviour. Additionally, we assume that consumable availability, bed days, and healthcare seeking behaviour continue based on historical trends.

We used WBGT projections for three different future climate scenarios (SSP1-2.6, SSP2-4.5, SSP5-8.5), which represent diverging warming scenarios (from least to most warming). To account for variations within each of these scenarios, we include an ensemble of the models with the lowest, median, and highest WBGT between 2026 and 2040.

## 3 Mechanisms of Adapting TLO

When including the impacts of WBGT on a health system, three factors should be considered. The first is the demand-driven change in utilisation caused by the increased prevalence of heat-sensitive conditions (heat stress, heat stroke) or the worsening of conditions related to heat (e.g., chronic kidney disease). The second is the consideration of the workforce, whose ability to deliver care may be impeded by high temperatures. Finally, there are changes in the healthcare seeking that may be related to WBGT. These are outlined in Figure 1.

**Figure 1:**
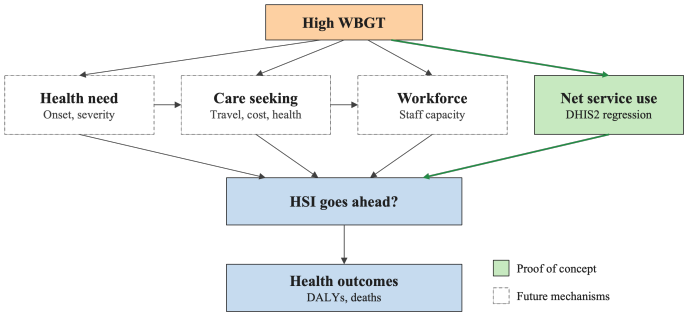
Mechanisms of WBGT-mediated impacts in the TLO model.

**Figure 2:**
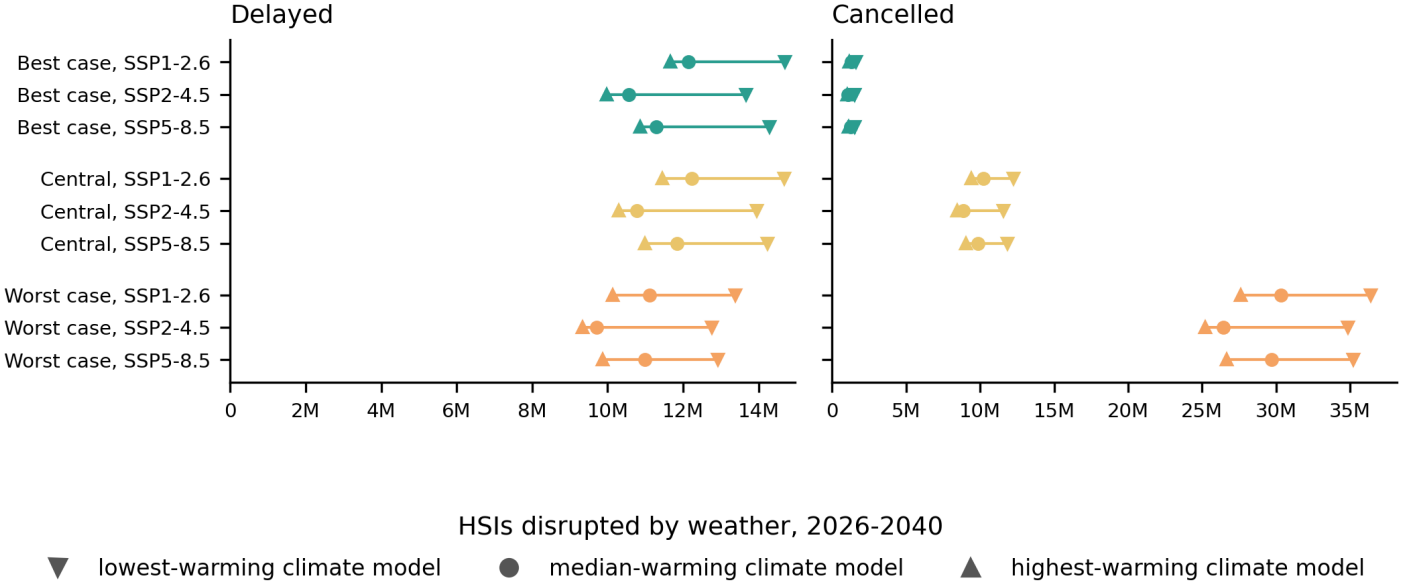
HSIs delayed and cancelled because of WBGT, 2026–2040, for each scenario and SSP. Markers show each climate model (median across runs).

### 3.1 Changes in health need - heat-related illnesses and worsening health

At present, there is no data available in Malawi on heat-related conditions such as heat stroke, heat exhaustion, or general heat stress. Studies from nearby countries are also lacking, though some estimates could be made using regional, ecological studies of mortality risk [12], or exposure–response relationships developed in other settings. To include a “Heat Stress” module in TLO, we need to model the requisite HSIs in the health system to allow treatment. These would compete for resources with the HSIs from the “background” epidemiology, allowing examination of the impact of heatwaves on health facility functioning and capacity.

The TLO framework is suitably flexible the dynamic interactions between WBGT and epidemiology. It models several conditions known to be affected by high WBGT, including neonatal, infant, and child mortality [4], stunting [22], and depression [16]. However, empirical exposure–response relationships for these do not exist in the Malawian context, partly because of a lack of data on sufficiently small temporal and spatial scales. This emphasises the need for more in-depth epidemiological studies in Malawi to allow for better estimates, but in some cases, it may be possible to use estimates from nearby countries, entered as risk factors for the onset or progression of these conditions.

As the data to which TLO is calibrated already include these relationships implicitly, making them explicit as part of recalibration would also allow the share of the current burden attributable to heat to be separated from the baseline rates.

### 3.2 Changes in supply

From the perspective of health providers, several studies have established exposure–response relationships between high WBGT and occupational heat stress (e.g. [8, 33, 6, 5]). Fewer report the same empirical relationships in healthcare settings, and none report them for sub-Saharan Africa. TLO already has an inbuilt mechanism to account for these impacts when health worker time is constrained, as it accounts for the daily capacity of healthcare workers in each facility. If this capacity is exhausted before a HSI can be run, the HSI is carried over to a later day, or is not delivered if it can no longer take place (e.g. the patient dies). We can decrease the capacity available for facilities experiencing high WBGT. We would then expect fewer HSIs to be seen each day, with downstream impacts on health and on further healthcare use that are also captured by TLO. Though we do not have an exposure–response relationship for healthcare workers in Malawi—again highlighting the need for additional studies—one estimated in other settings could be used in the meantime.

### 3.3 Changes in demand - healthcare seeking behaviour

One previous study has found that WBGT has varied impacts on the utilisation of elective services in Malawi [25]. In some instances, such as for antenatal- or postnatal- care (ANC and PNC respectively), there is a positive association between higher WBGT and recorded services. In others (cervical screening), there was a negative one. In neither case could the study provide a mechanistic understanding of the pathways that lead to these changes of use, though it is possible that in the case of the ANC and PNC, ill-health caused by higher WBGT drove utilisation. There are many corresponding causes for the decrease in observed appointments: many in Malawi travel on foot to appointments [29], which becomes more difficult in extreme heat. High temperatures - which can drive high WBGT - are associated with poorer crop yields [17], introducing financial constraints that can impact healthcare seeking behaviours.

Were this pathway to be included in TLO, it would enter through the probability of seeking care. For care that is driven by symptoms, TLO’s healthcare seeking behaviour module determines whether an individual seeks care based on their characteristics (e.g. age, sex, wealth, and urban or rural residence), and WBGT could enter this model as an additional term. As these probabilities are specific to each individual, the effect of WBGT could vary with wealth or place of residence, allowing examination of which groups are most affected. However, to parameterise this we would require data on why appointments are missed, which is not available in Malawi.

### 3.4 Data Requirements

To integrate WBGT-mediated changes to healthcare utilisation into the TLO model, a wide range of data are needed (Table1).

Of the three mechanisms set out above, a full WBGT integration would require epidemiological and occupational exposure–response data that do not yet exist for Malawi. As a proof of concept, we therefore implement only the net change in service use seen in DHIS2, for which coefficients can be estimated directly. We do not know why there are changes in service volume, but it is likely a product of more than one of the pathways above (e.g. reduced healthcare seeking combined with reduced capacity to provide care). A more explicit examination of the demand- and supply-side mechanisms will be explored in future work.

## 4 Proof of concept: WBGT-associated reductions in service use in the TLO model

### 4.1 Data

For reasons outlined in the introduction (such as the direct impacts of WBGT on health), we expect a large heterogeneity in the responses of service types to WBGT. We therefore focus on a subset of elective appointments available in DHIS2 [20] which were also used in [25]. One exception was outpatient days, which we use as a proxy for demand-driven care and include as a point of comparison.

We used data from between 2016 and 2024 (from 2019 for family planning and 2021 for cervical screening, when reporting became reliable); Table 2 details how these appointment types were mapped onto HSIs in the TLO model.

**Table 1:** Mechanisms and data requirements to model WBGT-health relationships in TLO.

| Mechanism | Integrating into TLO | Data requirement | Current Availability for Malawi |
|---|---|---|---|
| Heat-related illness | New module with its own HSIs | Incidence of heat stroke, heat exhaus-tion, heat stress | Unavailable |
| Worsening health | Disease-module risk of onset and progression | Disease-specific exposure–response estimates; recalibra-tion | Unavailable |
| Workforce ca-pacity | Daily HRH minutes per facility | WBGT–productivity relationship for health workers | Unavailable |
| Healthcare-seeking be-haviour | Probability of seek-ing care with high WBGT | Survey responses of why appointments are missed | Unavailable |
| Net change in recorded ser-vice use | Whether scheduled HSIs go ahead | WBGT–service use relationship | Available (DHIS2) |

**Table 2:** DHIS2 service indicators and the TLO HSIs to which their disruption probabilities are applied.

| DHIS2 indicator | TLO treatment ID |
|---|---|
| ANC total visits | AntenatalCare_Outpatient |
| PNC within 2 weeks | PostnatalCare_Maternal |
| Total family planning appointments | Contraception_Routine |
| OPD attendance | FirstAttendance_NonEmergency |
| Cervical screening | CervicalCancer_Screening_VIA, CervicalCancer_Screening_Xpert |

Only facilities reporting in at least 85% of months were included. Our exposure of interest was the monthly 5-day maximum daytime WBGT, which we calculated from hourly ERA5 data using the Liljegren method [15], as described in [25]. For projections, we used WBGT and precipitation from NEX-GDDP-CMIP6 under SSP1-2.6, SSP2-4.5 and SSP5-8.5, each with three climate models representing the lowest, median and highest projected warming scenarios (Table 3).

**Table 3:** CMIP6 models used for each SSP, selected as giving the lowest, median and highest projected change in WBGT over 2026-2040. All projections are from NEX-GDDP-CMIP6.

| SSP | Lowest | Median | Highest |
|---|---|---|---|
| SSP1-2.6 | MPI-ESM1-2-HR | MIROC6 | ACCESS-CM2 |
| SSP2-4.5 | MPI-ESM1-2-HR | ACCESS-CM2 | ACCESS-ESM1-5 |
| SSP5-8.5 | MPI-ESM1-2-HR | MIROC6 | ACCESS-CM2 |

### 4.2 The probability of disruption

The WeatherDisruptions module builds probabilities of disruption from two Poisson regression models: a baseline model without explicit consideration of WBGT, and a model that adds WBGT and its one-month lag. Both models include monthly precipitation - previously shown to impact appointment attendance [27] – and an indicator for the COVID-19 period [30], as well as several facility characteristics: who manages the facility (the government, the Christian Health Association of Malawi, or a private provider), whether it is urban or rural, its altitude, and the Euclidean distance to the nearest facility (both in metres). We included month and zone–year fixed effects to control for seasonality and regional trends over time. We clustered the standard errors at the grid-cell level, to account for shared exposures; full details are given in [25]. The change in service use with WBGT was non-linear, and a B-spline with three degrees of freedom was used to capture it.

For the TLO projections, we used the coefficients estimated over the historical period to project disruptions from 2026 to 2040, holding the zone–year effect at its 2024 value. So that TLO reproduces the fitted curve exactly without rebuilding the spline basis, we pre-calculated the exposure–response curve at 0.1°C increments across the range of WBGT observed in the fitting data. For projected WBGT outside this range, we extrapolated the response linearly, using the slope of the curve over its outermost 1°C.

We assume that WBGT does not directly change health need. As health workers’ time is not limiting in these simulations, every HSI that is due goes ahead unless its required equipment is unavailable; consumable availability affects what is delivered during a HSI, not whether it occurs.

WBGT-related disruptions add a separate check for the five services above: with probability *p*, the HSI does not go ahead. This occurs each time the HSI is due, and before the aforementioned equipment check. As *p* is estimated from the net change in service use recorded in DHIS2, it combines any WBGT-related reductions in supply and demand without separating them. Where higher WBGT was associated with more service use, *p* is set to zero, so increases in need or care-seeking are not modelled. The consequences of a disrupted HSI, such as follow-up appointments that are never scheduled, are then generated by TLO itself.

For each facility and month, the probability that a HSI will not go ahead is the proportional reduction in expected service use between the model without the WBGT term and with it; that is, *p* = max*{*0, (*µ̂*_0_ *− µ̂*_1_)*/µ̂*_0_*}*.

As an example of the scale of the number of disrupted appointments, Table 4 shows the average percentage disruption for each service amongst months where only a deficit in services was reported.

**Table 4:** Mean deficit in appointments for extreme-WBGT months (*≥* 90*^th^* percentile) amongst months and facilities that are estimated to have fewer services due to WBGT disruptions. The 90*^th^* is pooled across all facilities, but set for each indicator. Confidence intervals were estimated using a leave-one-cluster-out jackknife.

| Indicator | Hot deficit (%) | Number of hot months with only deficits |
|---|---|---|
| Outpatient Days | 1.51 (1.16 - 1.86) | 4088 |
| Total Cervical Screenings | 2.54 (2.05 - 3.03) | 1409 |
| Postnatal Checks conducted within 2 weeks | 3.08 (2.42 - 3.75) | 3451 |
| Total FP clients | 3.42 (2.86 - 3.98) | 3012 |
| Antenatal care | 1.02 (0.82 - 1.21) | 3153 |

Where the model with WBGT predicts more service use than the model without it, *p* is set to zero, so increases in need or care-seeking are not modelled. For ANC and PNC, where service use was positively associated with WBGT, disruptions therefore arise mainly in cooler months. These probabilities that are then used by the WeatherDisruptions module to determine whether an individual HSI is “weather disrupted”. To allow for variations in the underlying probabilities of disruption, we also include a parameter, *α*, which scales these probabilities and allows for sensitivity analysis (Section 4.4).

As TLO runs on a daily time step but the probabilities are monthly, every HSI scheduled at a facility in a given month is subject to that facility’s probability of disruption for that month.

### 4.3 Handling disruptions

Aside from the estimated probability of disruption, we include several other parameters that model the potential consequences of a disrupted HSI. These are detailed in [26], but will be described briefly here.

There are two potential outcomes if a HSI is determined to be disrupted: a HSI can be delayed to a later date, or it can be cancelled. Which occurs depends upon the individual’s healthcare seeking behaviour, and whether a facility can resume usual operations. Not much is known about how such behaviour changes if an initial attempt at accessing healthcare is disrupted by something like high WBGT. Therefore, to account for elasticity in response, we have included a parameter *β* that scales the probability of seeking healthcare as determined by the TLO’s parameterised healthcare seeking behaviour model.

If a HSI is delayed, it means the patient will seek healthcare at another point in time and the HSI has another opportunity to take place. Whether this occurs will depend on the severity of the condition, whether the condition has resolved by the time another HSI can occur (or, the patient dies), and characteristics of the patient that make them more or less likely to seek healthcare. These factors also contribute to the duration of the delay between the disruption and the new HSI attempt, which at its base is set at *δ* = 28 days (as the DHIS2 data is recorded at a monthly resolution), though it can be scaled by a factor *ε*.

The total delay, therefore, is calculated as:

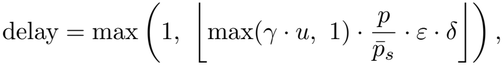

where *u* is the priority of the HSI (on a scale of 0–2, with 0 the most urgent), scaled by *γ* so that the most urgent HSIs receive the shortest delay; *p* is the probability of disruption for that facility and month; and *p̄_s_* =*Σp^2^/Σp* is the disruption-weighted mean probability of disruption for service *s* across all facility-months of the projections. A disrupted HSI is therefore delayed by *εδ* days on average, with longer delays in months with a higher probability of disruption.

Alternatively, the HSI may be cancelled, with no plans to reschedule it. This will happen if the individual does not seek care again (as determined by their care-seeking probability, scaled by *β*). The weather-disruption related parameters required to run TLO are described in Table 5.

**Table 5:**
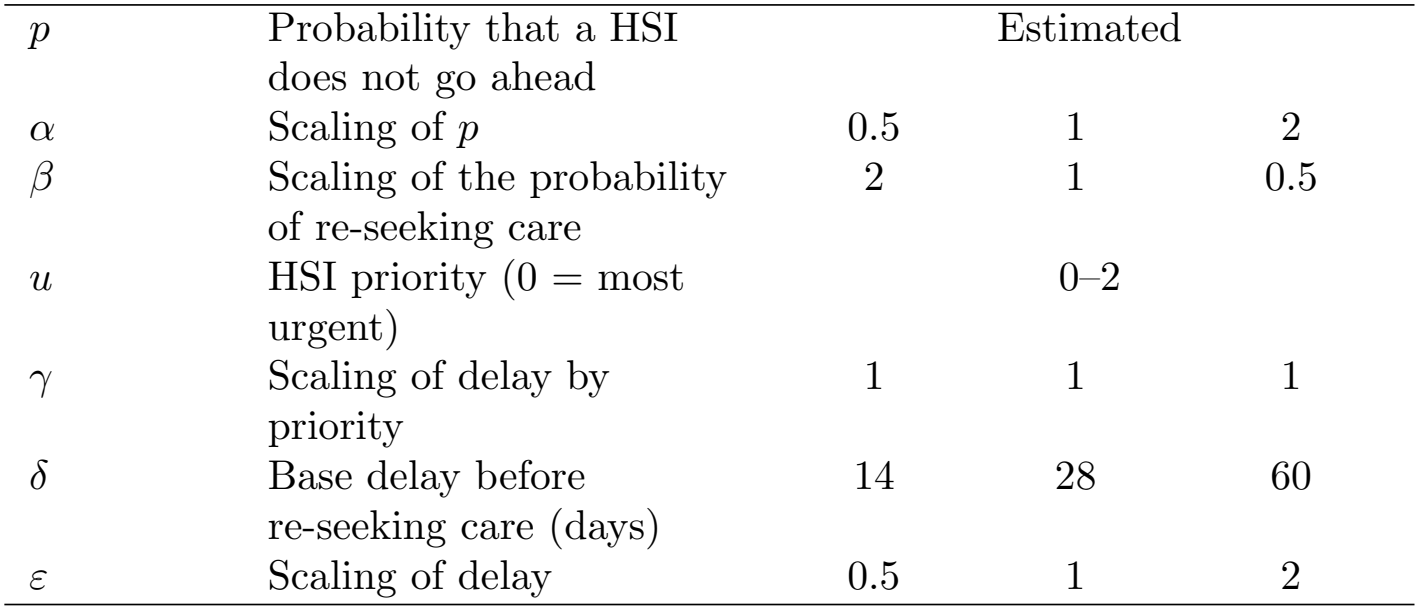
Parameters of the WeatherDisruptions module, and their values in each scenario (Section 4.4).

Delays or cancellations to appointments can have a cascade of consequences. Individuals may drop out of care completely, causing their health to deteriorate. As well as potentially worsening an individual’s health, if the HSI is related to an infectious disease, the individual may go on to cause further infections in the population, having a detrimental impact on population health. This will incur future HSIs, adding to the strain on health systems. TLO is well-placed to capture these consequences, as it links care to the progression of the related condition.

### 4.4 Scenarios

Little is known about how patients and facilities respond after a disruption. To account for that uncertainty, we therefore present three scenarios that range in severity (Table 5). In the “Central Scenario”, all scaling factors described above are set to 1 and the base delay is 28 days. In the “Best Case Scenario” that we present, disruptions are half as likely (*α* = 0.5), individuals are twice as likely to seek care again (*β* = 2), and delays are shorter (*δ* = 14 days, *ε* = 0.5), which all serve to mitigate the impact of disruptions. The “Worst Case” augments the impact of the disruption, as *α* = 2, *β* = 0.5, *δ* = 60 days, *ε* = 2.

Each set of parameters was run for each of the three SSPs and three climate models, alongside a run with no explicit WBGT disruptions, which served as a comparator.

### 4.5 Outcomes

Our primary metric of interest is the health impacts of missed or delayed WBGT appointments, which we measure in DALYs. We additionally report the total number of HSIs that are disrupted, including those that do not occur because of broken chains of referrals (a HSI may schedule subsequent HSIs, which do not occur if the original appointment does not occur).

## Data availability

The Thanzi La Onse model, including the WeatherDisruptions module, is open source and available at https://github.com/UCL/TLOmodel. The scenario file and analysis scripts used in this paper are in src/scripts/weather_disruptions/, and the code used to calculate WBGT and estimate the changes in service use is in src/scripts/climate_change_heat/; the fitted coefficients used by TLO are distributed with the model as resource files. ERA5 reanalysis data are available from the ECMWF [13], and NEX-GDDP-CMIP6 projections from NASA [31]. The facility-level DHIS2 service data are held by the Malawi Ministry of Health and are available on request from [office/contact], subject to their approval.

## Ethics statement

The Thanzi La Onse project received ethical approval from the College of Medicine Research Ethics Committee, Malawi (COMREC, P.10/19/2820). This study used only anonymised secondary data: aggregated, facility-level monthly service counts from DHIS2, publicly available climate data, and the publicly available, anonymised data used to parameterise the TLO model. As we did not use any individual-level data, individual informed consent was therefore not required.

## 5 Results

In this section, we demonstrate sample results that could be generated by the combined WBGT-disruption - TLO model, and show that it reproduces the disruptions estimated from DHIS2.

As a proof of principle, we first verify that the disruptions input from the estimated WBGT disruptions are recovered by the TLO model (Figure 3). Interestingly, we find that when looking at overall disruptions, and not only those that were initially delayed or cancelled, the fall in HSIs that ran is much larger than the number of HSIs delayed or cancelled (Figure 4). This is because TLO captures the impact disrupted chains of referrals, which means appointments are never scheduled or an individual falls out of care.

**Figure 3:**
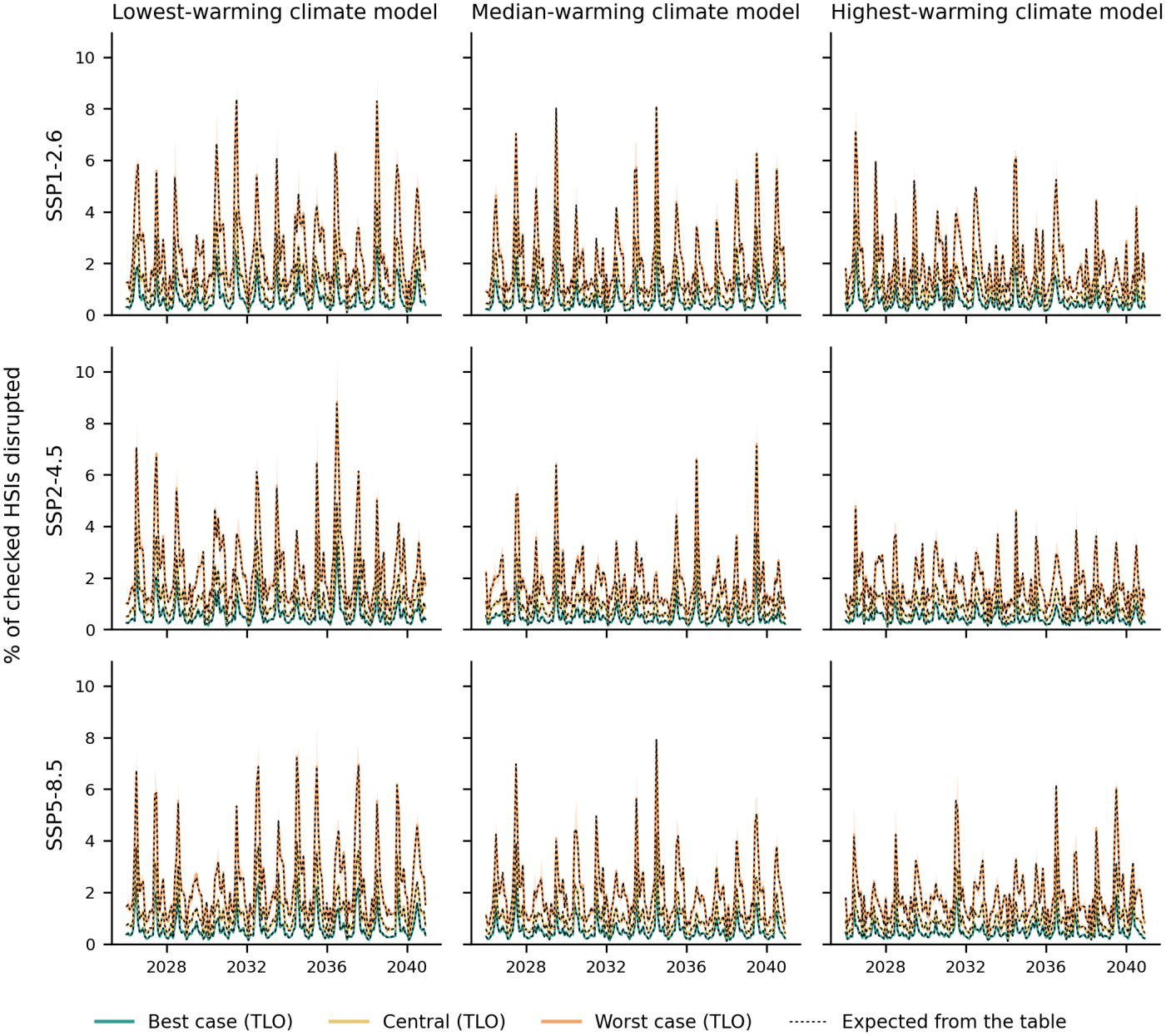
Percentage of checked HSIs delayed or cancelled each month in TLO (coloured lines: median across runs; shading: lowest to highest run) and the percentage expected from the estimated disruption probabilities (black dashed lines), for each SSP and climate model, 2026–2040.

**Figure 4:**
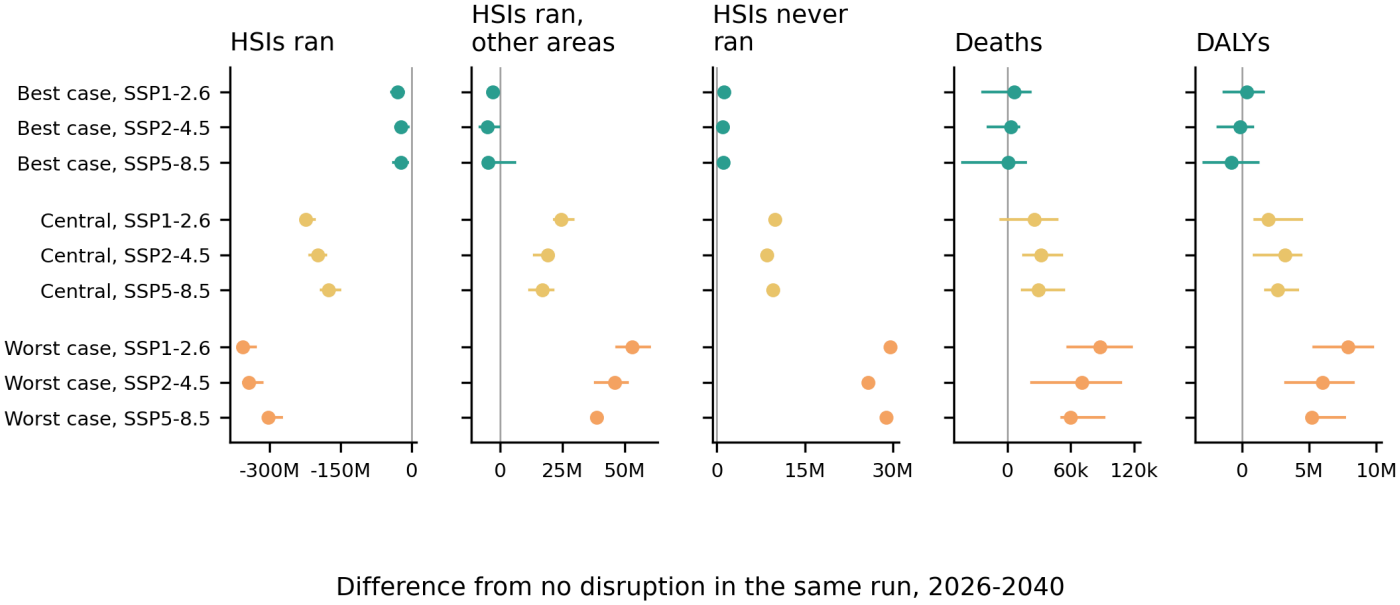
Difference from the no-disruption run in HSIs that ran (all, and in treatment areas that WBGT does not disrupt directly), HSIs that never ran, deaths and DALYs, 2026–2040, for each scenario and SSP (median-warming climate model). Points show the median and lines the 95% interval across runs.

A primary advantage of the TLO model is its ability to capture the health consequence of appointments. Figure 4 shows the difference in DALYs between a “No-disruption” run of TLO, where there are no assumptions around WBGT disruptions, and a “WBGT-explicit” run. Figure 5 shows that, when broken down by cause, there are several causes for which the WBGT-mediated missed care impacted DALYs in the “Central” or “Worst Case” scenarios. Compared to a no-WBGT-disruption scenario, there were generally higher DALYs for causes related to acute illnesses (such as childhood diarrhoea, lower respiratory infections). Neonatal disorders and maternal disorders were also impacted, potentially because they are more impacted by long delays in re-scheduled care that lead to cancellations. There is an additional, indirect route to causing more DALYs: as contraception is one of the services impacted, and missing appointments of contraception scheduling is associated with stopping use of contraception completely, there are more pregnancies and children. This may be why delivery care and childhood vaccination (EPI) HSIs rose by about 4% in the “Central” scenario and by about 10% and 9% in the “Worst Case” scenario (Figure 8).

**Figure 5:**
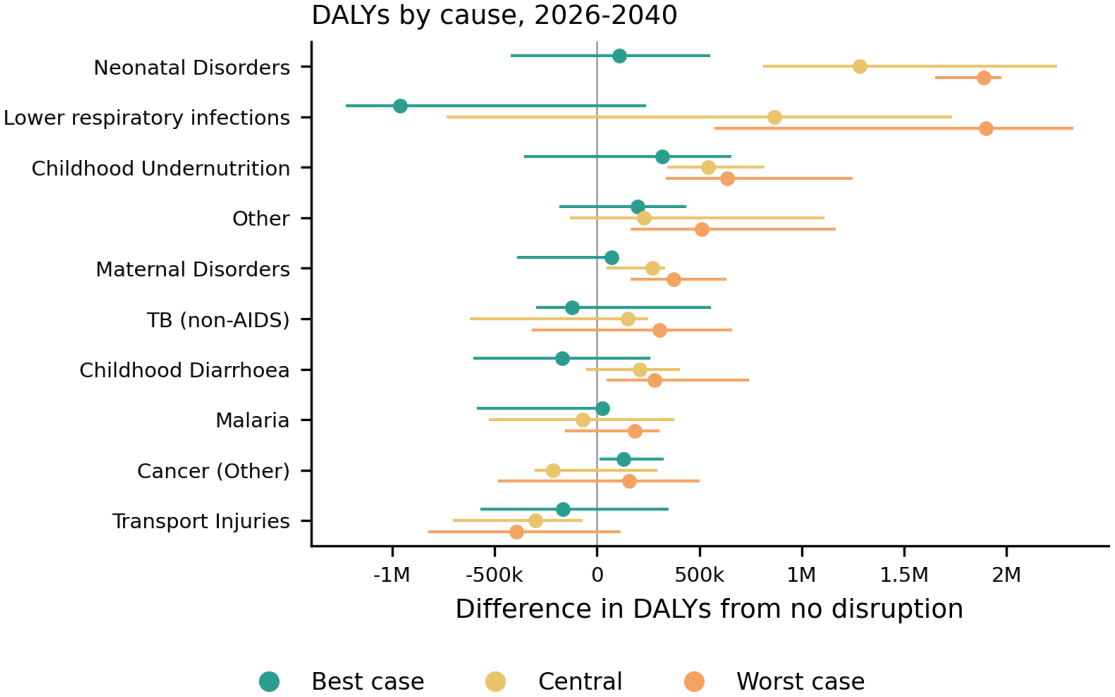
Difference in DALYs from the no-disruption run, by cause, 2026–2040. The ten causes with the largest differences are shown (SSP2-4.5, median-warming climate model); points show the median and lines the 95% interval across runs.

As well as examining the overall disruption rate, we also consider the overall deficit in HSIs compared to the no-disruption run (Figure 6). This deficit accounts for the appointments that were directly cancelled, but also those lost because of the broken chain of HSIs. It is for this latter reason that Family Planning sees the biggest drop in HSI volume (14% and 25% in the central and worst-case scenarios). Post-natal appointments were more affected by cancellations than delays (Figure 7) due to the short window during which they can happen (within 2 days in the TLO model, after which they expire).

**Figure 6:**
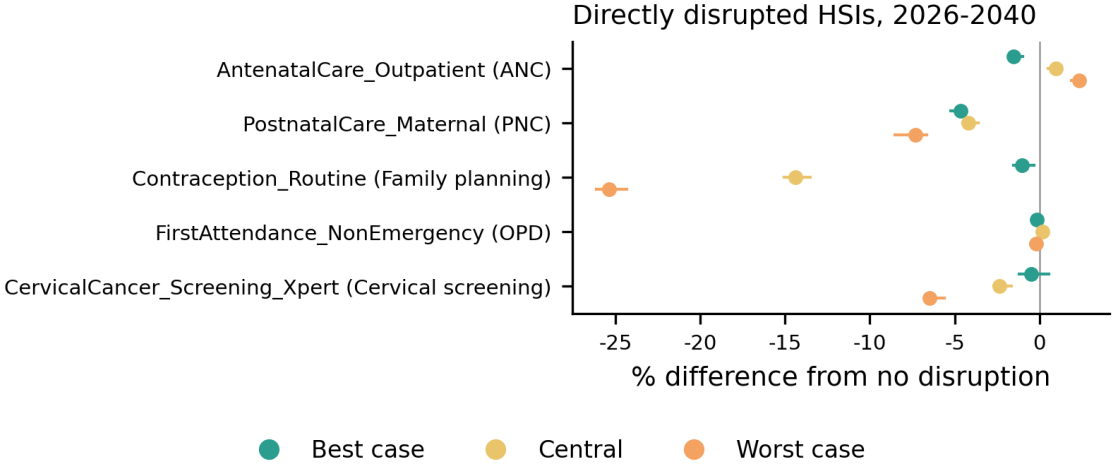
Percentage change in the HSIs that WBGT disrupts directly, compared with the no-disruption run, 2026–2040.

**Figure 7:**
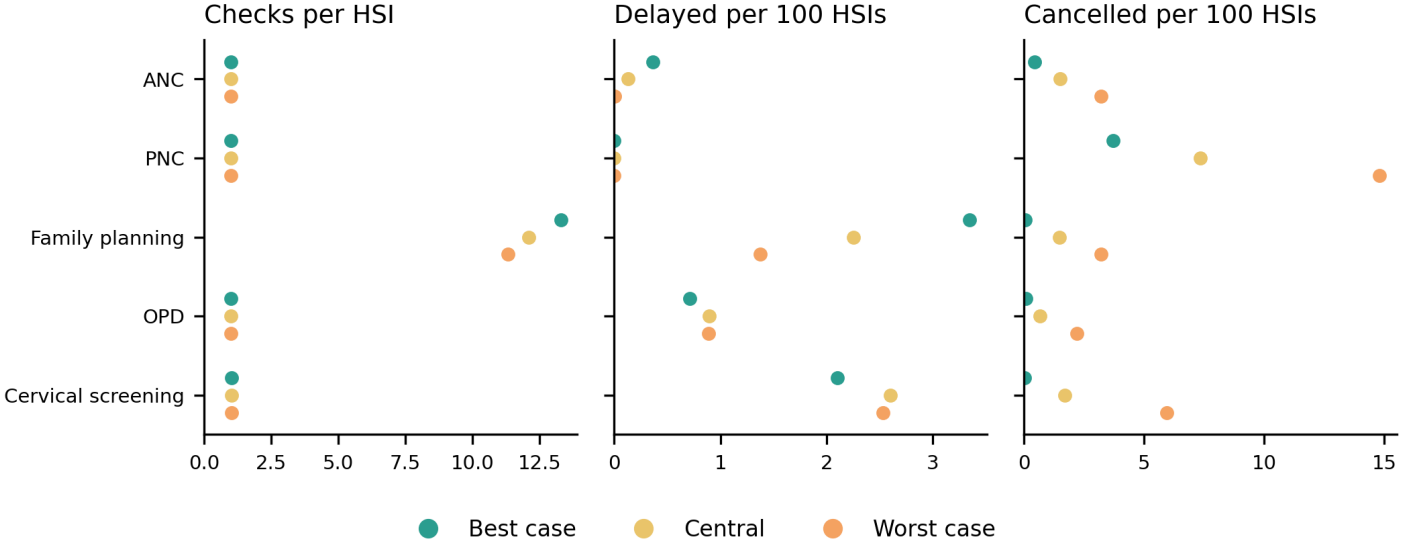
Checks, delays and cancellations per HSI for each disrupted service, 2026–2040. An HSI is checked each time it is due, so it can be checked more than once, for example after a delay.

**Figure 8:**
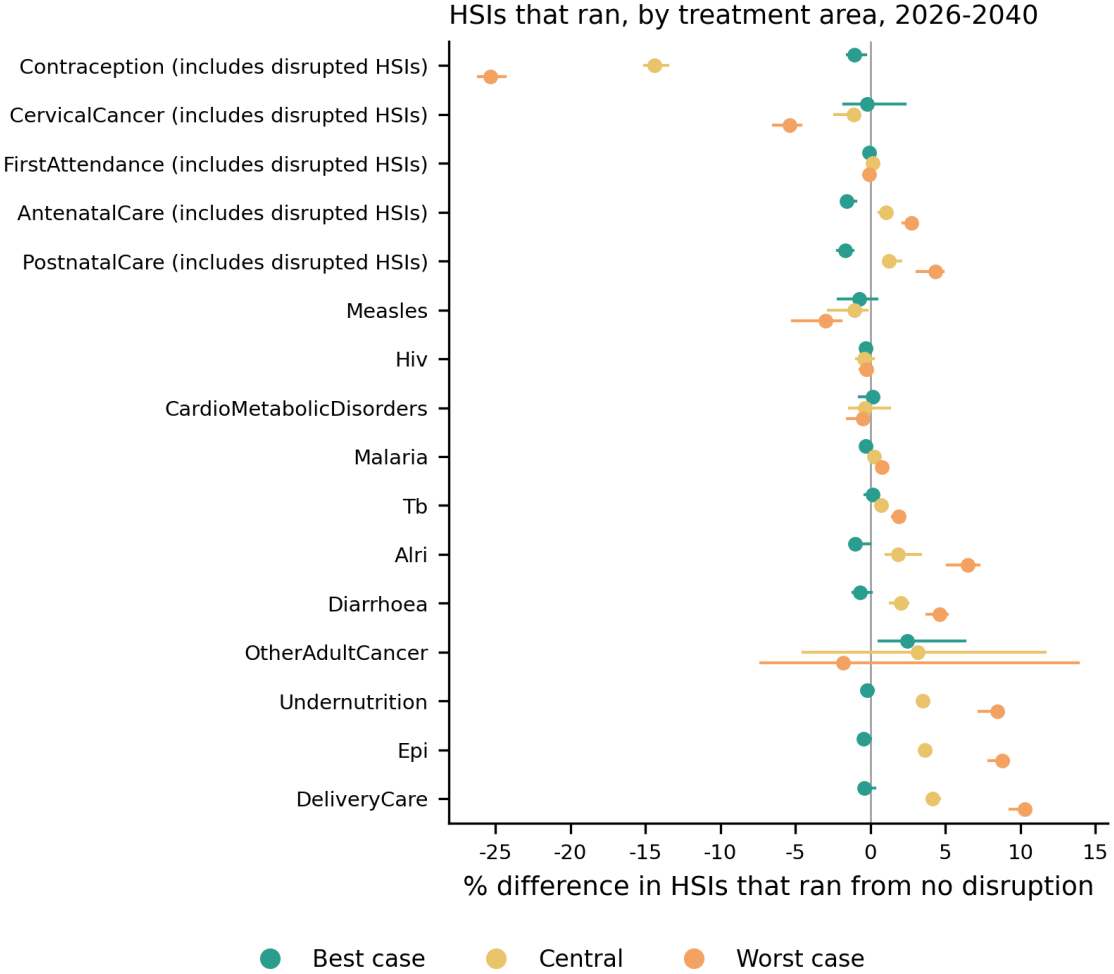
Percentage change in HSIs that ran, by treatment area, compared with the no-disruption run, 2026–2040. Areas marked “includes disrupted HSIs” contain HSIs that WBGT disrupts directly; the others change only through consequences of the direct interruptions.

There is more variation within the SSP scenarios than between them (Figure 2), which may be due to the short-term nature of the runs: over the next few decades, differences between emissions scenarios are small compared with differences between climate models [11], and the three climate models within each SSP were chosen to span the lowest to highest projected change in WBGT (Table 3).

## 6 Discussion

In this paper, we demonstrate the importance of having a combined health system-epidemiological-climate model for capturing both the health and health system impact of WBGT disruptions. Having such a model has allowed us to quantify the subsequent health impact of WBGT-mediated disruptions to care, and showed that past the initial disruption, the health impacts are significant. Focusing solely on the initial exposure-response relationships misses this impact, and simpler epidemiological models miss the influence of health system resources.

### 6.1 Why does this matter for resilience?

Most studies that consider the impacts of climate change on health system resilience, stop short of being able to quantify the impacts on health. Even where this is done, and recommendations are made (moving staff, preparing to have more beds ready, etc.), to our knowledge there are no quantitative evaluations, making it difficult to assess if these are indeed the best course of action.

Additionally, though the impacts of high temperatures and associated metrics are often considered in terms of surge capacity, or the aforementioned impact of heat on healthcare workers’ ability to safely work, resilience must also consider the implications of missed appointments. Those who do not turn up on a hot day may turn up on another, creating a lagged increase in demand. If they do not, catch-up campaigns may be needed for services such as vaccinations. Other conditions may worsen, both due to the lack of care and impact of the high temperatures.

The framework also allows consideration of trade-offs that occur within the health system. When a disrupted appointment is rescheduled, and such catch-up appointments may displace other care, especially in settings with already-limited capacity. This is even before considering the increased demand that may be associated with high WBGT. With a constrained health system, TLO can quantify the opportunity cost for handling such displacement, which would not be possible in separate models of WBGT and health.

The integrated TLO framework can also capture the co-benefits of health system strengthening on climate resilience. Investments that are not explicitly part of a climate resilience strategy, such as additional health workers, more reliable supply chains or systems to follow up missed appointments, may also make care more resilient to high WBGT. These co-benefits can be captured by TLO, and demonstrate which aspects of health system strengthening are also the most impactful to prepare for climate change. Ensuring that these co-benefits are maximally utilised is especially important under constrained resource allocation. That TLO can account for both aspects means that we can evaluate climate adaptations as general mechanisms for health system strengthening, too. In the absence of proper consideration of these impacts, future resource allocation that aims to mitigate or prevent the ill effects of high WBGT on health may be misguided and produce suboptimal results.

### 6.2 Limitations and Future work

There are some limitations to the proof-of-concept implementation of the framework, primarily related to the data available. The DHIS2 data has limited utility because of its time resolution - short-term disruptions or delays would not show up in monthly data. There was also a lot of missing data, and only including facilities with more complete records will introduce systematic biases towards better-funded facilities.

There are additional limitations associated with the climate data. The monthly resolution of the health data necessitated deriving monthly metrics of WBGT, but many weather events are experienced at daily or sub-daily timescales: monthly metrics obscure these effects. General Circulation Models have also been shown to have biases over the African continent [24].

Additionally, WBGT is derived from several measurements, allowing for compounding of biases. The CMIP6 data additionally shows systematic cold biases compared to the ERA5 data, impacting our projections. WBGT may also be experienced quite locally, and where an individual is indoors, their local shading, mechanical cooling mechanisms, amongst other conditions, will impact how. Even with its widespread use, there is debate as to whether WBGT alone is a suitable metric for heat stress: future studies could include other metrics, such as the Heat Index or the Universal Thermal Climate Index.

In this example, we do not allow for adaptations over time: we assume that infrastructure remains constant over time, but in reality, there may be changes in the accessibility of health facilities, or how health facilities manage extreme temperature events.

Future work will extend the proof of concept in several directions. First, the remaining pathways can be added as data become available: WBGT as a risk factor in the relevant disease modules, and reduced daily health worker capacity in a constrained health system, which would also capture care displaced by catch-up appointments. Second, as *p* was set to zero wherever WBGT was associated with more service use, increases in need or care-seeking were not modelled; representing these explicitly would complete the picture for services such as ANC and PNC. Third, data on whether and when people seek care again after a missed appointment would narrow the range between the best- and worst-case scenarios, as would daily or weekly service data that capture short disruptions. Fourth, driving the model with historical WBGT would allow simulated service use to be validated against DHIS2. Finally, adaptation measures, such as facility cooling, follow-up of missed appointments, or catch-up campaigns, can be represented through the disruption parameters, costed, and compared with the health opportunity cost of the same resources, and the WBGT and precipitation drivers combined to model compound events.

## 7 Conclusion

Extreme heat affects health directly, but also through the health system: through the people who need care, the people who provide it, and whether care is sought at all. In this paper, we have set out a framework for mechanistically representing each of these pathways in the TLO model and the data each would require, and implemented one of them as a proof of concept: WBGT-associated reductions in service use. We found that the biggest impact of these missed appointments came through broken chains of care: for example, directly-disrupted family planning appointments caused an overall reduction of 14%. TLO’s integrated health-demographic-health system framework captured an additional, interesting consequence of this loss. Reduced family planning appointments were associated with more pregnancies which increased demand for delivery and child health care. This effort has also highlighted the need for more data, and as data to parameterise the remaining pathways become available, the same framework can be used to quantify the full health-system impact of rising WBGT in Malawi, and to identify which investments in the health system would best protect health as temperatures rise.

